# Self-Reported Health Symptoms, Risk Perceptions, and Willingness to Participate in Biospecimen and Neuroimaging Research in Artisanal Gold Mining-Impacted Communities in Ghana

**DOI:** 10.64898/2026.12.16.26370505

**Authors:** AD Piersson, JA Zubatoure, EK Effah, L Kwofie, AR Lopez, ST Quartei, JG Amlalo, R Tadokera, M Asamani, S-Q Dotse

## Abstract

Artisanal and small-scale mining (ASGM) drives environmental contamination and neurotoxic exposure in Ghana, yet community risk perception and research readiness are poorly characterised. In this study, we conducted a cross-sectional study to assess symptom burden, perceived vulnerability, and biomarker/neuroimaging participation willingness among Obuasi (Ashanti Region, n = 297) and Tarkwa (Western Region, n = 301) residents in Ghana using structured questionnaires. Overall, the most frequent problems were stomach cramps/pain (56.2%) and fatigue (51.2%). Slightly less than half of respondents reported frequent illness attributed to contaminated water (48%) and food (47.8%). Paradoxically, most respondents perceived low personal vulnerability to related diseases. Most respondents perceived high symptoms associated with heavy metal exposures to health and wellbeing (62.9%) and prioritized routine water/food testing (70.6%) as the most preferred government intervention. Slightly more than half of participants were willing to provide urine (55.7%) and blood (52.3%), undergo brain imaging (65.7%), and permit data use for artificial intelligence. Gastrointestinal symptoms (pain, vomiting, diarrhoea) reduced willingness for urine/blood/hair samples; vomiting and cramps lowered nail donation. Fatigue, conversely, increased brain imaging/artificial intelligence consent. Frequent food-related illness (≥2 episodes/12 months) further decreased urine/blood/nail willingness. Perceived vulnerability to water/food-borne disease, and unsafe food perception, boosted willingness to provide biospecimen. In Obuasi, food/water contamination concern predicted lower willingness to provide urine (absent in Tarkwa). In Obuasi, concerns about food and water contamination were associated with lower willingness to provide urine samples; this association was not observed in Tarkwa. Concern about water source contamination increased willingness to volunteer nail sample. The community differences reveal ASGM experience heterogeneity yet strong neuroscience research openness. Tailored risk communication to communities and biomarkers/neuroimaging study design may be crucial to guide participation.

## INTRODUCTION

Artisanal and small-scale gold mining (ASGM) accounts for 40% of gold production in Ghana (Twumasi-Anokye, 2025) and sustains livelihoods for over 1 million people amid high unemployment (Arhin, 2024), yet unleash profound environmental and health crises. Ghana tops the ranking of Africa’s largest gold producers generating over $10 billion in export revenue in 2025 (Ghana Gold Board, 2025a, 2025b; African Gold Report, 2025). Commercial-scale gold mining began in 1897 near Obuasi in the Ashanti region and Ghana also has the largest open pit gold mine in Africa by size, 200km² Tarkwa mine in the Western Region (International Trade Administration, 2025). These operations rely on rudimentary mercury (Hg) amalgamation and cyanide leaching, releasing toxic heavy metals including Hg, arsenic (As), lead (Pb), and cadmium (Cd) into soil, water, and air (Amuah et al., 2025; Darko et al., 2019; Obiri et al., 2016). Surveillance conducted by the Food and Drugs Authority (FDA), in collaboration with United Nations Children’s Fund across all sixteen administrative regions in Ghana has also shown high levels of Hg, Pb and Cd in turmeric, cereal mixes, bentonite clay (ayilor), and kohl (“Kaji Kaji”) (Food and Drugs Authority, 2026). Additionally, a study measuring radioactivity concentrations of naturally occurring radioactive materials (uranium-238, thorium-228 and 232, potassium-40 and radium-226) in mining communities, irrigation water, and farmlands reported that Excess Lifetime Cancer Risk value of water samples was 1.6 times higher than the acceptable limit (1.16×10⁻³) (Faanu et al., 2024). The study suggests elevated carcinogenic potential from mining-derived radionuclides.

Illegal mining, locally termed “galamsey” in Ghana is a major source of widespread heavy metal pollution and contamination, leading to devastation of Ghana’s ecosystems, polluting drinking water supplies including rivers (i.e., the Pra, Ankobra, and Bonsa) beyond safe limits and rendering farmlands infertile. In Obuasi and Tarkwa, mining footprints overlap densely populated communities, where surface water - used by 70% of households - exhibits elevated Hg and As levels (Bedu-Addo et al., 2024). The health impact of mining on surrounding communities in Ghana, via chronic heavy metal exposure manifests as a spectrum of mirroring toxicity profiles. Mercury vapor inhalation causes neurological woes including tremors, dizziness, headaches, and cognitive deficits (Taux et al., 2022) while ingestion yields gastrointestinal distress and renal impairment (Wu et al., 2024a). Arsenic correlates with skin lesions, peripheral neuropathy, and cancers (Hunt et al., 2014); lead with hypertension, anaemia, and abdominal pain (Yang et al., 2020; Ge et al., 2023); cadmium with proteinuria and bone fragility (Lei et al., 2024). Studies in Ghanaian ASGM sites document high burdens of symptoms directly and indirectly related to ASGM, which includes occupational injuries, noise-related effects, poor nutrition, cardiorespiratory diseases, and vector-borne diseases (Quarm et al., 2022; Bansa et al., 2015). Documented health impacts of mining on surrounding communities include increased risk of malaria, skin diseases, diarrhoea, fever, colds, catarrh, risk of stroke, heart attack, haematopoiesis, and cancer (Quarm et al., 2022; Obiri et al., 2016). A cross-sectional study in two community hospitals serving mining-affected populations in distinct regions of Ghana also reported breast-milk concentrations of Hg, As and Pb in infants that exceeded WHO health-based guideline values (Bansa et al., 2017). However, quantifying symptom burden remains challenging in low-resource settings, where self-reports offer accessible proxies for epidemiological surveillance.

Biomedical imaging offers substantial potential for objective diagnosis and screening for heavy metal toxicity, allowing in vivo visualization of metal deposition and related tissue injury using cross-sectional modalities such as magnetic resonance imaging (MRI) and computed tomography (Corbo et al., 2025; Kanda et al., 2016). Concurrently, analysis of biological fluids (e.g., blood and urine) remains the primary approach for screening, detecting, and monitoring toxic heavy metal exposure over time. However, in communities highly vulnerable to such exposure, the acceptability of research protocols that combine biomedical imaging with collection of biological specimens is not well characterized, and willingness to participate in these studies therefore remains largely unknown.

This study interrogates ASGM footprints in Obuasi and Tarkwa on self-reported heavy metal toxicity symptoms, symptom burden, community perceptions, and biomedical imaging research willingness. Building on this work, we anticipate leveraging our findings to design a large-scale, population-based biomedical imaging research protocol that integrates biomarkers derived from biological fluids with cross-sectional imaging (e.g., MRI) to delineate specific organ injuries associated with heavy metal toxicity. In addition, we aim to characterize how these injuries evolve over time, and elucidate the trajectory of secondary damage or progression of different injury phenotypes.

## METHODS

### Study Design and Setting

This cross-sectional survey aimed to assess self-reported symptoms of heavy metal toxicity, symptom burden, community perceptions of environmental risks, and readiness for biomedical imaging research in two gold mining-impacted communities in southern Ghana: Obuasi and Tarkwa. Data collection occurred from November, 2025 – February, 2026, targeting adults aged ≥18 years residing within active artisanal and small-scale gold mining (ASGM, or galamsey) sites.

### Geographical Location

Obuasi, located in the Ashanti Region, lies approximately 64 km south-southwest of Kumasi and 300 km northwest of Accra (Figure 1). Situated in the Paleoproterozoic Birimian Supergroup, rich in metavolcanics and metasediments hosting mesothermal quartz-vein gold deposits, it is home to the historic Obuasi Mine (AngloGold Ashanti), one of Africa’s largest underground operations, alongside pervasive galamsey. Geographic coordinates of Obuasi is 6.201° N (Latitude) 1.691° W (Longitude) (Geo Countries, 2026a). The area features undulating hills, seasonal rivers (e.g., Fena), and intensive ASGM, leading to severe water and soil contamination from mercury and cyanide use. Population density exceeds 2,000/km², with mining dominating the economy but exacerbating land degradation and community displacement.

**Figure 1.**
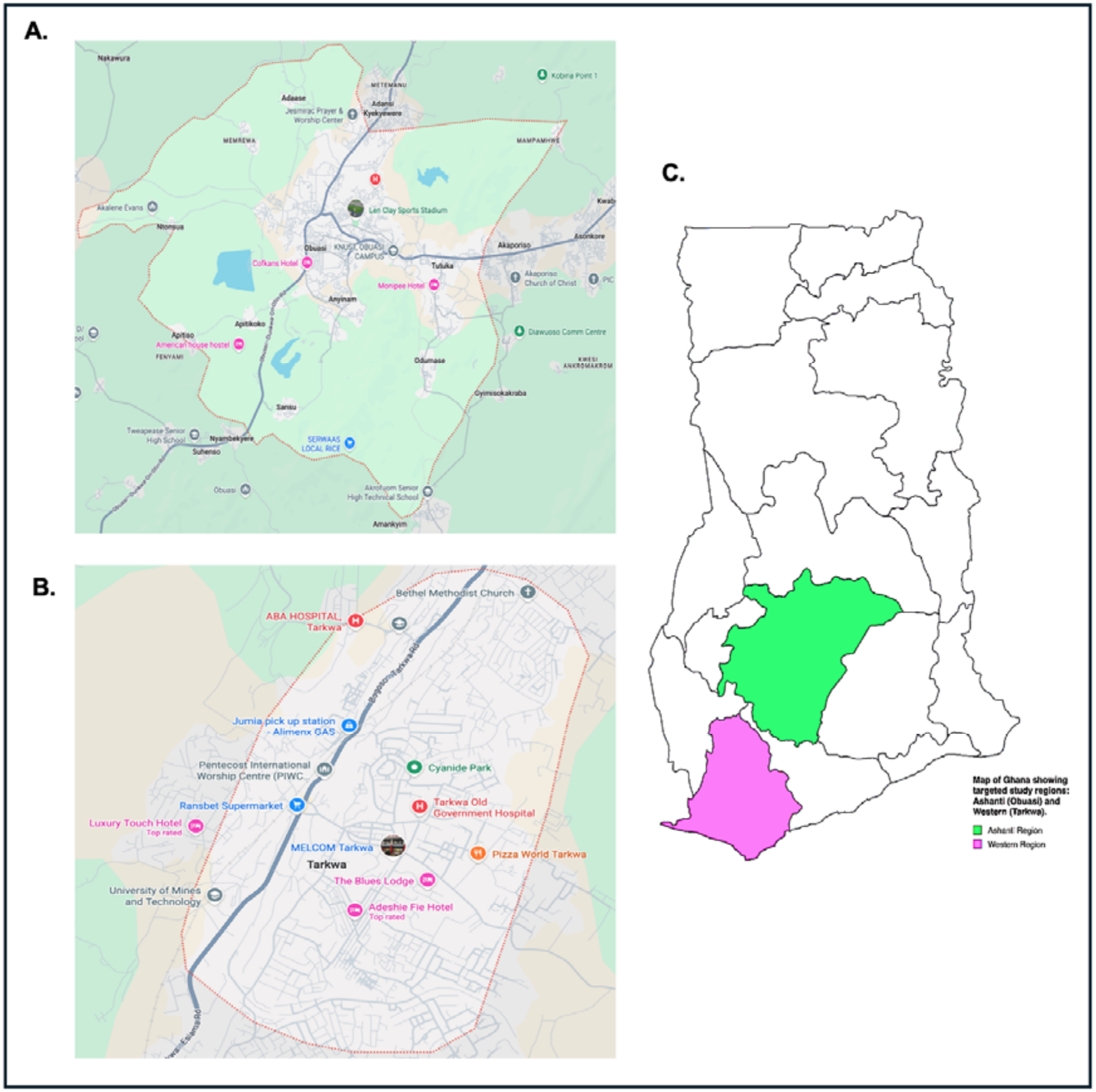
Study sites in Ghana: (A) Obuasi (Ashanti Region; Geographic Coordinates of Obuasi, Ashanti, Ghana is 6.201° N (Latitude) 1.691° W (Longitude)), (B) Tarkwa (Western Region; 5.302° N (Latitude) 1.993° W (Longitude)), and (C) Ghana overview map showing relative locations of regions∼220 km apart. Precise site locations generated from Google Maps while regional boundaries was generated using MapChart.net.

Tarkwa, in the Western Region is ∼200 km southwest of Obuasi, anchors the Tarkwaian Group - a clastic sedimentary sequence of conglomerates and quartzites favouring paleoplacer deposits (Figure 1). Geographic Coordinates of Tarkwa is 5.302° N (Latitude) 1.993° W (Longitude) (Geo Countries, 2026b). It hosts major open-pit operations (e.g., Gold Fields’ Tarkwa Mine, AngloGold’s Iduapriem) amid rampant galamsey along rivers like the Ankobra and Mansi. Lower elevation and tropical rainforest climate amplify flooding and siltation, with flatter terrain enabling expansive surface mining but higher groundwater vulnerability. Tarkwa-Nsuaem Municipality spans 230 km², with denser vegetation remnants than Obuasi, yet faces parallel pollution hotspots.

### Participants and Sampling

#### Sample Size Determination

The sample size for this survey was determined using Cochran’s formula for estimating proportions in cross-sectional studies, which is appropriate for community-based surveys where the primary outcomes are perceptions or attitudes.

Step 1: Cochran’s Formula

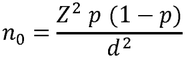

Where:

- *n*_0_= required sample size
- *Z*= Z-score corresponding to the desired confidence level (1.96 for 95%)
- *p*= estimated proportion of the population with the attribute of interest
- *d*= margin of error (precision)

Step 2: Parameter Assumptions

- Confidence level: 95% → *Z* = 1.96
- Estimated proportion: *p* = 0.5 (used when true prevalence is unknown and gives the maximum sample size)
- Margin of error: *d* = 0.04 (4% precision; corresponding to effect size)

Step 3: Calculation

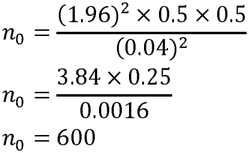

Allocation Across Communities

The total calculated sample size of 600 participants was evenly divided across the two study communities, resulting in 300 participants per community. Overall, using convenient sampling, 598 adults participated (Obuasi, n = 297; Tarkwa, n = 301) who had resided in the communities for at least 1 year. We highlight that participants who were directly involved in ASGM were also included.

### Data Collection

Trained enumerators administered a structured questionnaire in the local language, Twi or English. Sections included:

- Demographics
- Self-reported health status and vulnerability
- Public concern for health in relation to heavy metal exposure
- Willingness to participate in biomedical research in relation to the risk of symptoms associated with heavy metal exposures due to galamsey

### Statistical Analysis

Data was collected using hard copy questionnaire which were later extracted into Google Form for ease of summary, and subsequently exported to Microsoft Excel for cleaning and analysis. The Real Statistics Resource Pack (version Rel 9.7), an Excel add-on for robust statistical computation was used for the analysis. Descriptive statistics provided an initial summary of participant characteristics and key outcomes. To probe deeper relationships, we fitted multivariable logistic regression models evaluating how self-reported symptoms, cumulative symptom burden, water/food-related illness history, perceived vulnerability and safety of water/food sources, and public health concerns predicted three critical endpoints: willingness to donate biospecimens (urine, blood, nails, or hair), readiness to undergo brain imaging, and consent to use de-identified data for artificial intelligence (AI)-driven analyses in heavy metal toxicity research. The regression coefficients (β) represent log-odds estimates from the logistic regression model. We reported the β, odds ratios (ORs), with 95% confidence intervals (CIs). Each model was adjusted for the following potential confounders - age, sex, education level, primary occupation, and monthly income. Statistical significance was defined at p<0.05.

### Ethical Considerations

Ethical approval was secured from the York St John University Research Ethics Committee, School of Health Sciences (approval number: ETH2526-0051), and in Ghana, the Obuasi Municipal Assembly, Ashanti Region (reference number: OMA.01/10/20) and Tarkwa Nsuaem Municipal Assembly, Western Region (reference number: TNMA.22/10/05/49) granted approvals for the study to proceed. Within Obuasi and Tarkwa mining communities, trained enumerators distributed hardcopy, self-administered questionnaires following standardised protocols. To ensure accessibility for illiterate participants, the questionnaires were translated into the local language and administered orally. Participation remained entirely voluntary, informed consent was obtained through direct reading and signature for literate participants, and through a verbal explanation witnessed by an impartial third party with a thumbprint or mark for illiterate participants. To safeguard participant confidentiality and comply with ethical standards, all data were fully anonymised at source..

## RESULTS

In Table 1, among the 598 participants, most were aged 18–34 years, with a similar age distribution in both communities except for a higher proportion of participants ≥45 years in Tarkwa (p = 0.049). Sex distribution differed markedly: Obuasi had predominantly male respondents, whereas Tarkwa had predominantly female respondents (p < 0.0001). Monthly income did not differ between communities, with similar proportions earning < GH¢ 2,000 and ≥ GH¢ 2,000 (p = 0.966). Educational level varied significantly, with a greater proportion of highly educated participants in Tarkwa than in Obuasi (p < 0.001). Employment status also differed, with more employed and fewer unemployed participants in Tarkwa compared with Obuasi (p = 0.003).

**Table 1.** Sociodemographic characteristics of respondents.

| Characteristics | ALL (n = 598) | Obuasi;<br>297 (50%) | Tarkwa; n = 301 (50) | *p*-value |
|---|---|---|---|---|
| Age |  |  |  |  |
| 18-34 | 415 | 216/415 (52) | 199 (48) | 0.079 |
| 35-44 | 102 | 49 (48) | 53 (52) | 0.718 |
| ≥45 | 81 | 32 (40) | 49 (60) | 0.049* |
| Sex |  |  |  |  |
| Male | 327 | 222 (68) | 105 (32) | <0.0001* |
| Female | 271 | 75 (68) | 196 (72) | <0.0001* |
| Monthly Income |  |  |  |  |
| < GH¢ 2,000 | 373 | 185 (50) | 188 (50) | 0.966 |
| ≥ GH¢ 2,000 | 225 | 112 (50) | 113 (50) | 0.966 |
| Education |  |  |  |  |
| Low education | 460 | 248 (54) | 212 (46) | <0.001* |
| High education | 138 | 49 (36) | 89 (64) | <0.001* |
| Occupation |  |  |  |  |
| Employed | 395 | 179 (45) | 216 (55) | 0.003* |
| Unemployed | 203 | 118 (58) | 85 (42) | 0.003* |

number in parenthesis indicates percentage, rounded to the nearest whole number; \*p-value < 0.05 (significant differences between respondents in Obuasi and Tarkwa).

Figure 2 shows the percentage of respondents with symptoms associated with heavy metal exposures. Overall, the most frequent problems were stomach cramps/pain (56.2%) and fatigue (51.2%).

**Figure 2.**
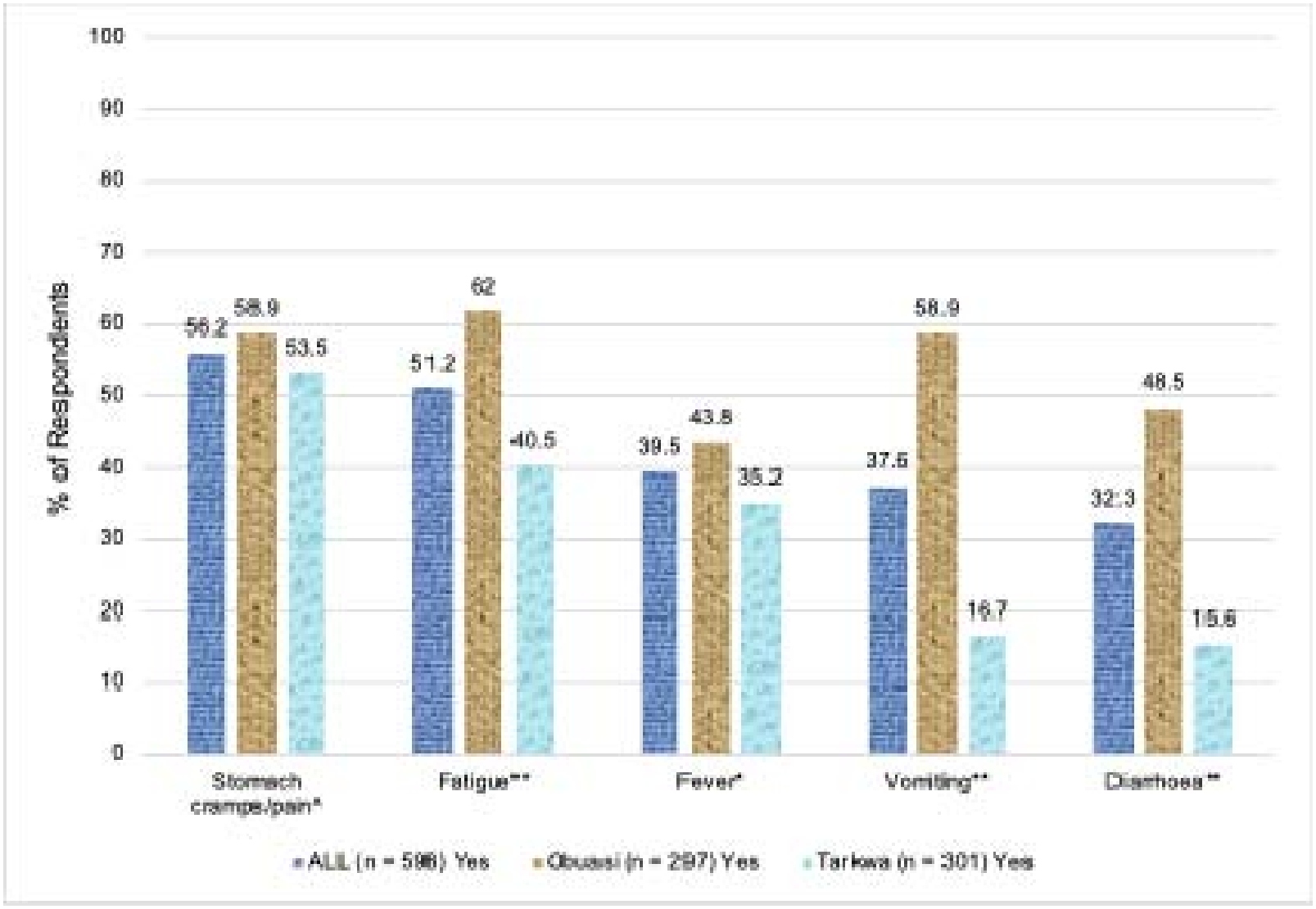
Plot shows prevalence of self-reported symptoms in the past 12 months. *: p = 0.032; **: p <0.0001; ^: p = 0.181 (difference between participants in Obuasi and Tarkwa).

In **Table 2**, those who experienced stomach cramps/pain, vomiting, and diarrhoea in the past 12 months showed less willingness to provide urine, blood, and hair sample for biomedical imaging research related to symptoms associated with heavy metal exposures. In contrast, participants who experienced stomach cramps/pains (OR =0.64) and vomiting (OR = 0.49) in the past 12 months were less likely to provide a nail sample. Participants who experienced stomach cramps in the past 12 months were less likely to be willing to participate in brain imaging (OR = 0.63) and allow their data to be used for AI (OR = 0.47) as opposed to participants who reported fatigue who were more likely to be willing to participate in brain imaging (OR = 1.93) and allow data use for AI (OR = 1.55).

**Table 2.**
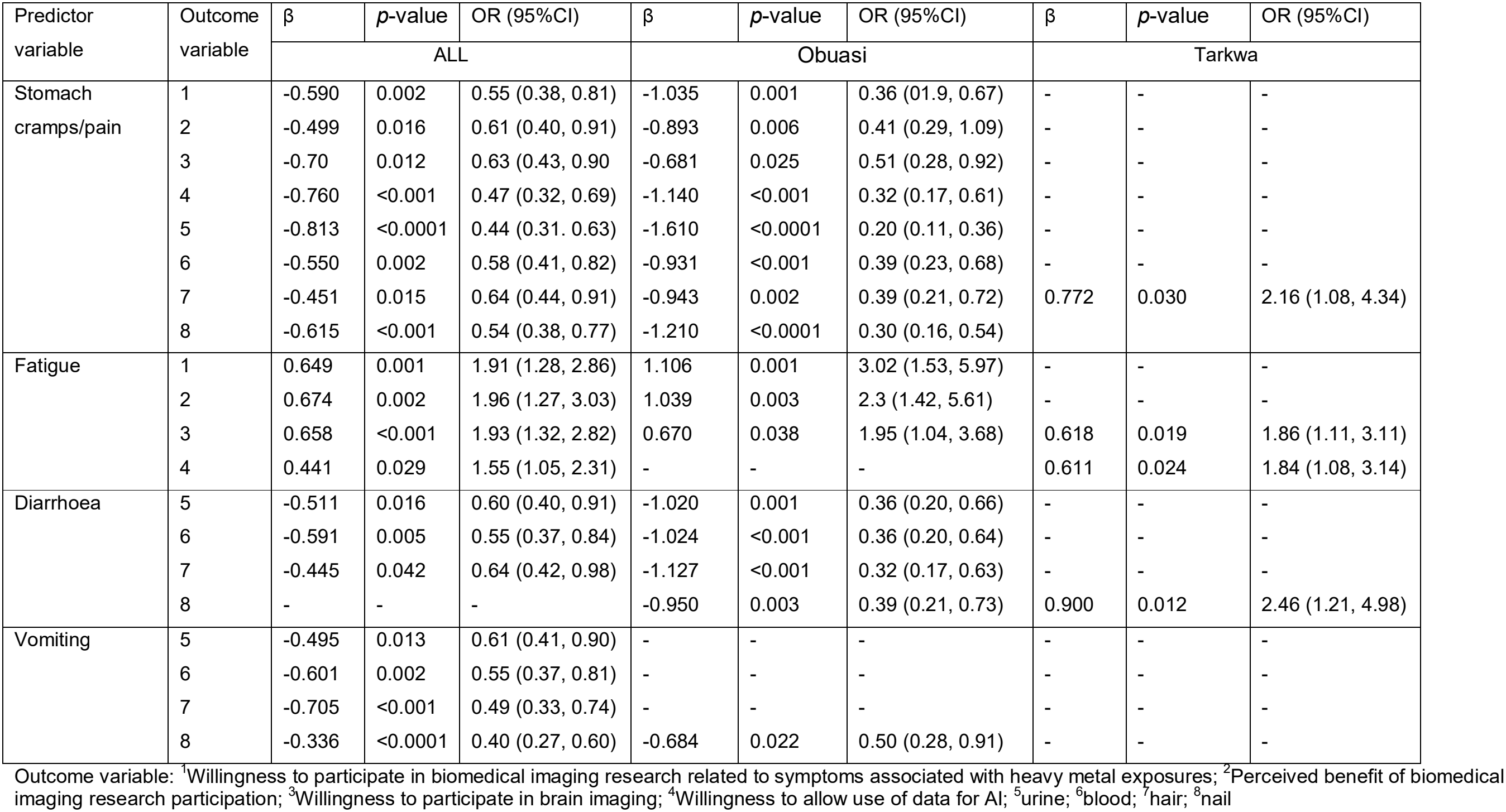
Willingness to participate in biomedical research in relation to the risk of symptoms associated with heavy metal exposures due to galamsey.

In Figure 3, of the respondents, overall, 49.2% reported one symptom, while 20.4% at least two, 10.2% at least three, 5.0% at least four, and 15.2% at least five.

**Figure 3.**
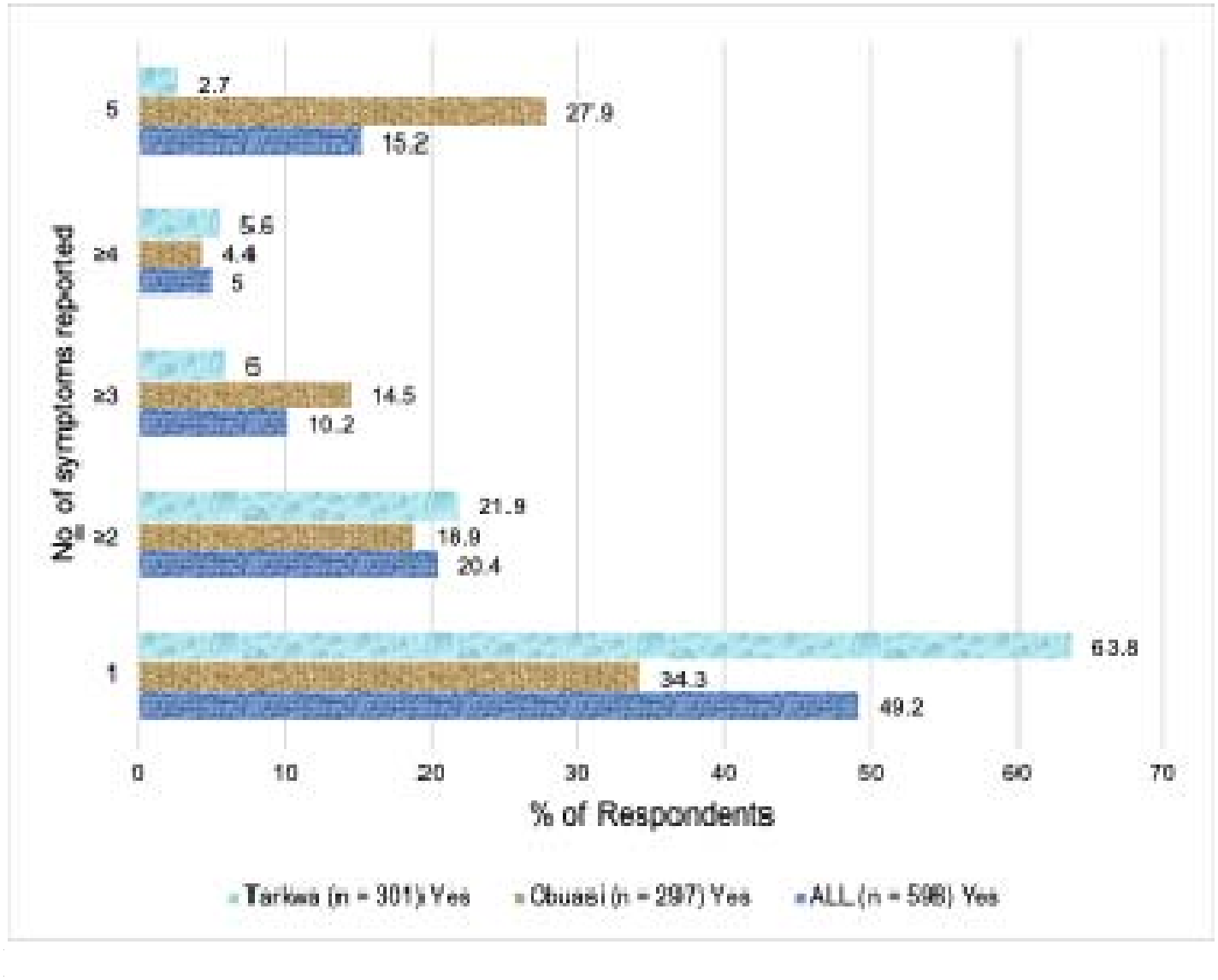
Plot shows participant symptom burden: number of symptoms reported in the past 12 months

In Table 3, individuals who have more frequent food-related illness were less willing to provide urine, blood, and nail sample. In contrast, those who felt more vulnerable to water or food-related diseases were more likely to volunteer for urine, blood, and nail sampling. Individuals who reported that their food was unsafe were more than twice as likely to be willing to provide a urine, blood, and nail sample. In contrast, participants who felt more vulnerable to water or food-related diseases were 1.36 times more likely to provide hair sampling. Similarly, those who reported that their food was unsafe were 2.72 times more likely to be willing to provide hair sample. While we observed that individuals who have had more frequent food-related illness were less also found that those who reported that their drinking water was unsafe were less willing to participate in brain imaging imaging, we also found that those who reported that their drinking water was unsafe were less willing to participate in brain imaging and allow their data to be used for AI.

**Table 3.** willingness to participate in biomedical research in relation to the risk of symptoms associated with heavy metal exposures due to galamsey.

| Predictor variable | Outcome variable | β | *p*-value | OR (95%CI) | β | *p*-value | OR (95%CI) |
|  |  | ALL |  |  | Obuasi |  |  |
|---|---|---|---|---|---|---|---|
| Frequency of illness due to contaminated food | 1 | -0.567 | 0.014 | 0.57 (0.36, 0.89) | - | - | - |
|  | 2 | -0.501 | 0.027 | 1.76 (1.38, 2.24) | - | - | - |
|  | 3 | -0.453 | 0.049 | 0.64 (0.40, 1.00) | - | - | - |
| Vulnerability to water or food-related diseases | 1 | 0.652 | <0.0001 | 1.92 (1.50, 2.46) | 0.990 | <0.0001 | 2.69 (1.94, 3.75) |
|  | 2 | 0.563 | <0.0001 | 1.76 (1.38, 2.24) | 0.826 | <0.0001 | 2.28 (1.66, 3.14) |
|  | 3 | 0.475 | <0.001 | 1.61 (1.25, 2.06) | 0.706 | <0.0001 | 2.03 (1.45, 2.83) |
|  | 4 | 0.311 | 0.014 | 1.36 (1.07, 1.75) | 0.431 | 0.011 | 1.54 (1.10, 2.15) |
|  | 5 | - | - | - | 0.395 | 0.026 | 1.48 (1.05, 2.10) |
| Unsafe food | 1 | 1.085 | <0.001 | 2.96 (1.71, 5.11) | 1.775 | <0.001 | 5.90 (2.35, 14.81) |
|  | 2 | 0.844 | 0.001 | 2.33 (1.39, 3.90) | 1.296 | 0.002 | 3.65 (1.63, 8.17 |
|  | 3 | 0.903 | <0.001 | 2.47 (1.47, 4.13) | 1.047 | 0.009 | 2.85 (1.30, 6.24) |
|  | 4 | 1.002 | <0.001 | 2.72 (1.62, 4.57) | 0.863 | 0.029 | 2.37 (1.09, 5.16) |

Outcome variable: <sup>1</sup>urine; <sup>2</sup>blood; <sup>3</sup>nail; <sup>4</sup>hair; <sup>5</sup>Willingness to participate in brain imaging

In Figure 4, slightly less than half of respondents reported experiencing illness attributed to contaminated water (48%) and contaminated food (∼48%). In contrast, slightly more than half perceived themselves as having low vulnerability to water- or food-borne diseases (61.2%), and approximately 66% and 56% respectively rated their water and food as unsafe. We observed statistically significant differences between the two communities across all indicators: participants in Obuasi reported a higher frequency of illness due to contaminated water and food, as well as higher levels of perceived water and food unsafety, compared with participants in Tarkwa.

**Figure 4.**
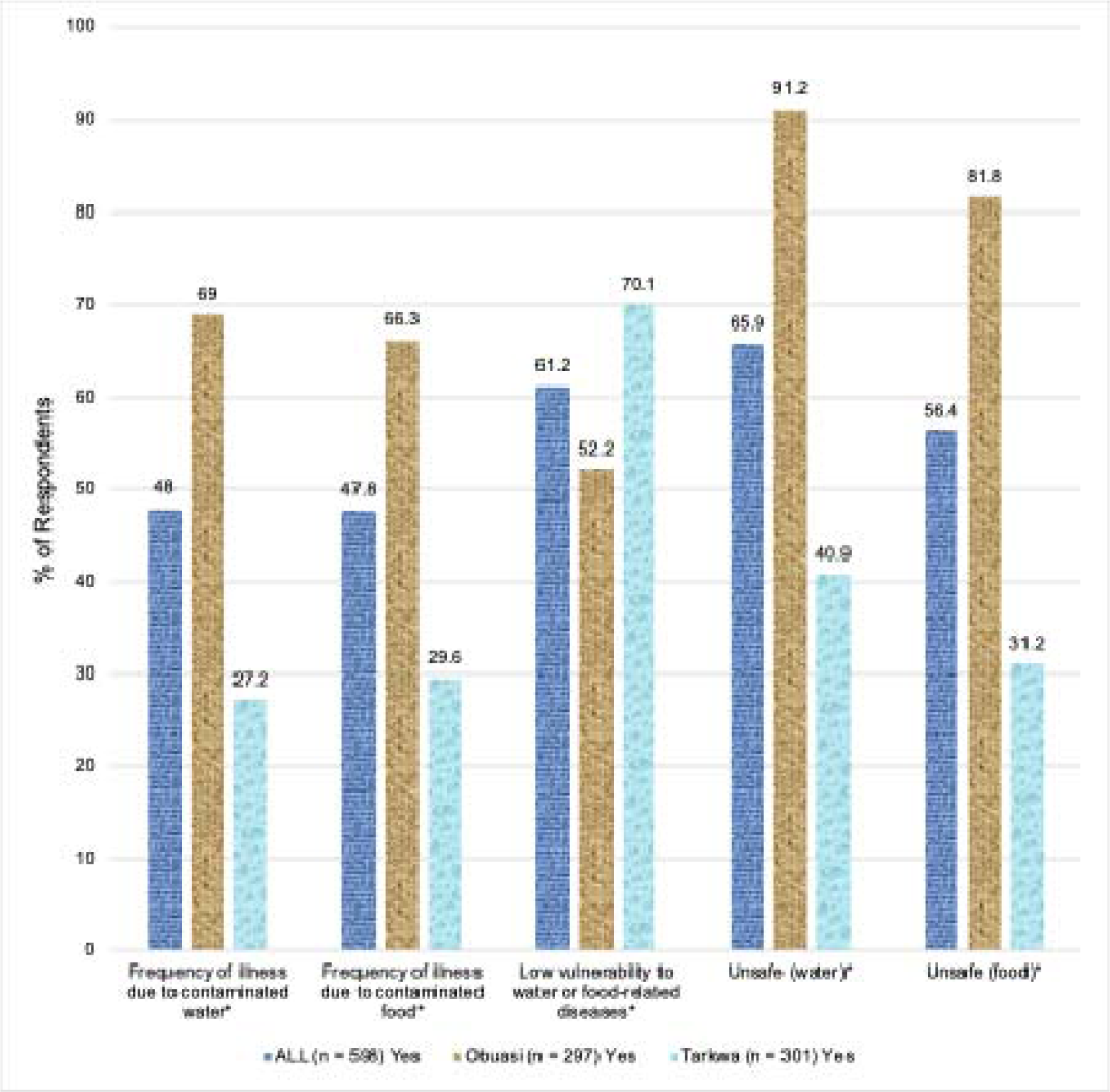
Percentage of respondents with experience of water/food-related illness, vulnerability, and safety of water/food. *p <0.0001 (significant difference between participants in Obuasi and Tarkwa).

In Figure 5, we observed that overall, most respondents indicated a high risk of symptoms associated with heavy metal exposures (due to illegal mining activities) to their health and wellbeing (62.9%) and compares with the response from those in Obuasi (58.2%) and Tarkwa (67.4%). We also noted a high concern about the contamination of water sources due to illegal mining activities overall (56.4%) which again compares with those who also indicated high concern in Obuasi (51.5%) and Tarkwa (69.1%). there was high concern regarding food/water consumed being contaminated with toxic heavy metal (60.4%) with those in Tarkwa showing more concern (69%) over those in Obuasi (52%).

**Figure 5.**
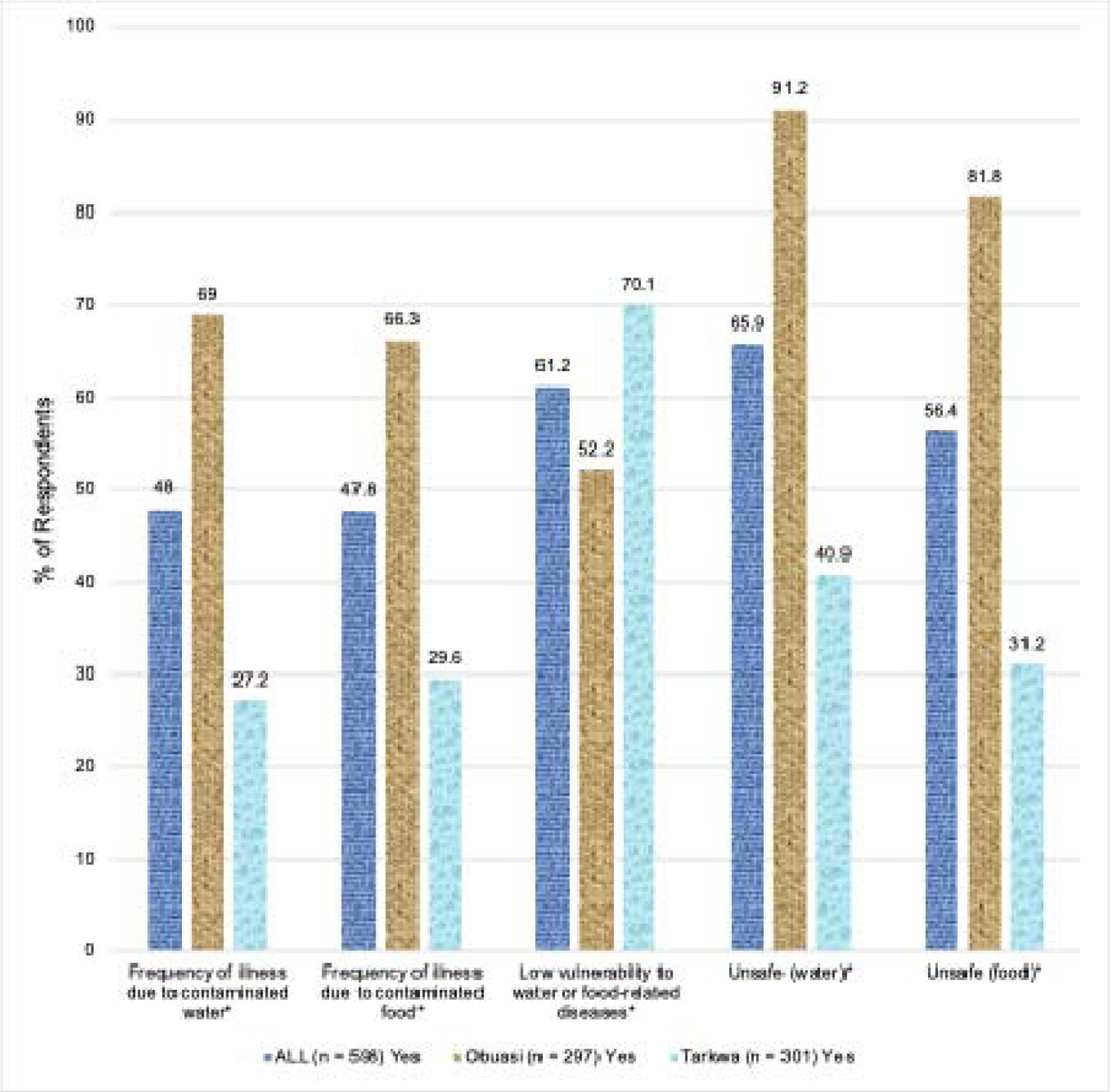
Plot shows public concern for health in relation to heavy metal exposure. *: p = 0.020; **: p <0.0001 (significant difference between participants in Obuasi and Tarkwa).

In Figure 6, when we asked participants to select top 3 measures they would like the government to take to address heavy metal contamination, overall, the 1^st^, 2^nd^, and 3^rd^ measures were to conduct regular testing and monitoring of water and food for heavy metals, invest in advanced water treatment and purification technologies, and to enhance public awareness campaigns about the risks of heavy metal contamination. In contrast, those in Obuasi prioritised investment in advanced water treatment and purification technologies followed by to conduct regular testing and monitoring of water and food for heavy metals, and to enhance public awareness campaigns about the risks of heavy metal contamination. Then, those in Tarkwa mostly selected to conduct regular testing and monitoring of water and food for heavy metals, followed by to enhance public awareness campaigns about the risks of heavy metal contamination and to invest in advanced water treatment and purification technologies.

**Figure 6.**
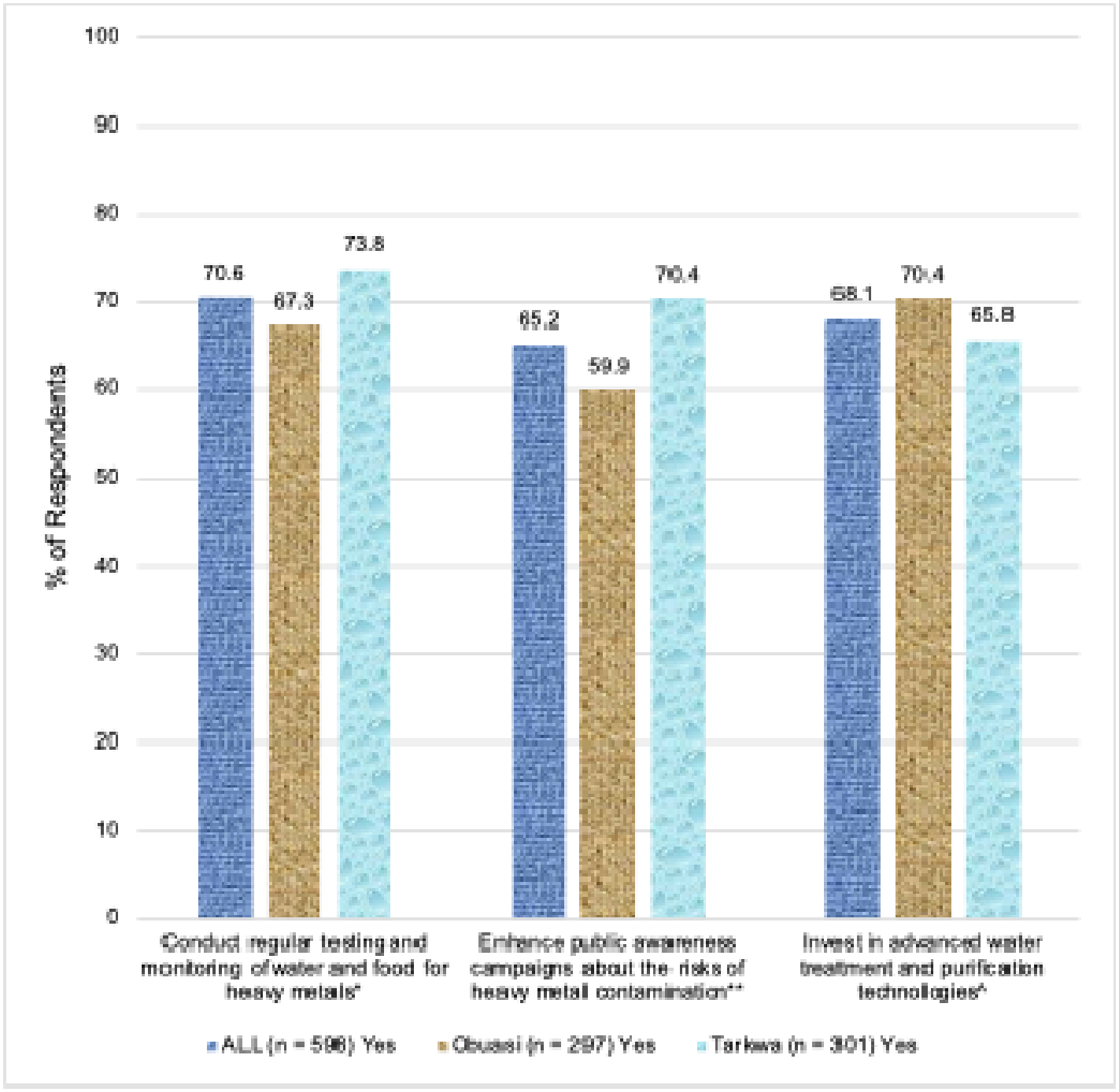
Plot shows measures respondent indicated government to take to address heavy metal contamination. *: p = 0.085; **: p = 0.007; ^: p = 0.229 (difference between participants in Obuasi and Tarkwa).

In Table 4, overall individuals who reported higher concern about contamination of water sources due to illegal mining activities were significantly more likely to provide a nail sample (OR = 1.47) and specifically only in Obuasi. However, none of the factors were predictive of the willingness to participate in brain imaging and allow use of data for AI in both sites.

**Table 4.** Public concern for health in relation to heavy metal exposure.

| Predictor variable | Outcome variable | β | *p*-value | OR (95%CI) | β | *p*-value | OR (95%CI) |
|  |  | ALL |  |  | Obuasi |  |  |
|---|---|---|---|---|---|---|---|
| Concerned that food/water consumed may be contaminated with toxic heavy metals from illegal mining activities | Urine | - | - | - | -0.395 | 0.044 | 0.67 (0.46, 0.99) |
| Concern about the contamination of water sources due to illegal mining activities | Nail | 0.385 | 0.010 | 1.47 (1.10, 1.97) | 0.616 | 0.012 | 1.85 (1.14, 2.99) |

In Figure 7, Similar pattern was observed among respondents in both communities. Most indicated their willingness to participate in biomedical imaging research related to symptoms associated with heavy metal exposures (69.9%) and believe participating can help address the health impacts of heavy metal poisoning (75.1%). Similar pattern was observed among respondents in both communities. For biospecimen, overall, participants were more willing to provide urine (55.7%) and blood (52.3%) with a strong willingness to participate in brain imaging (65.7%) and allow their data to be used for AI (68.9%). Similarly, we observed a high willingness among respondents in both communities.

**Figure 7.**
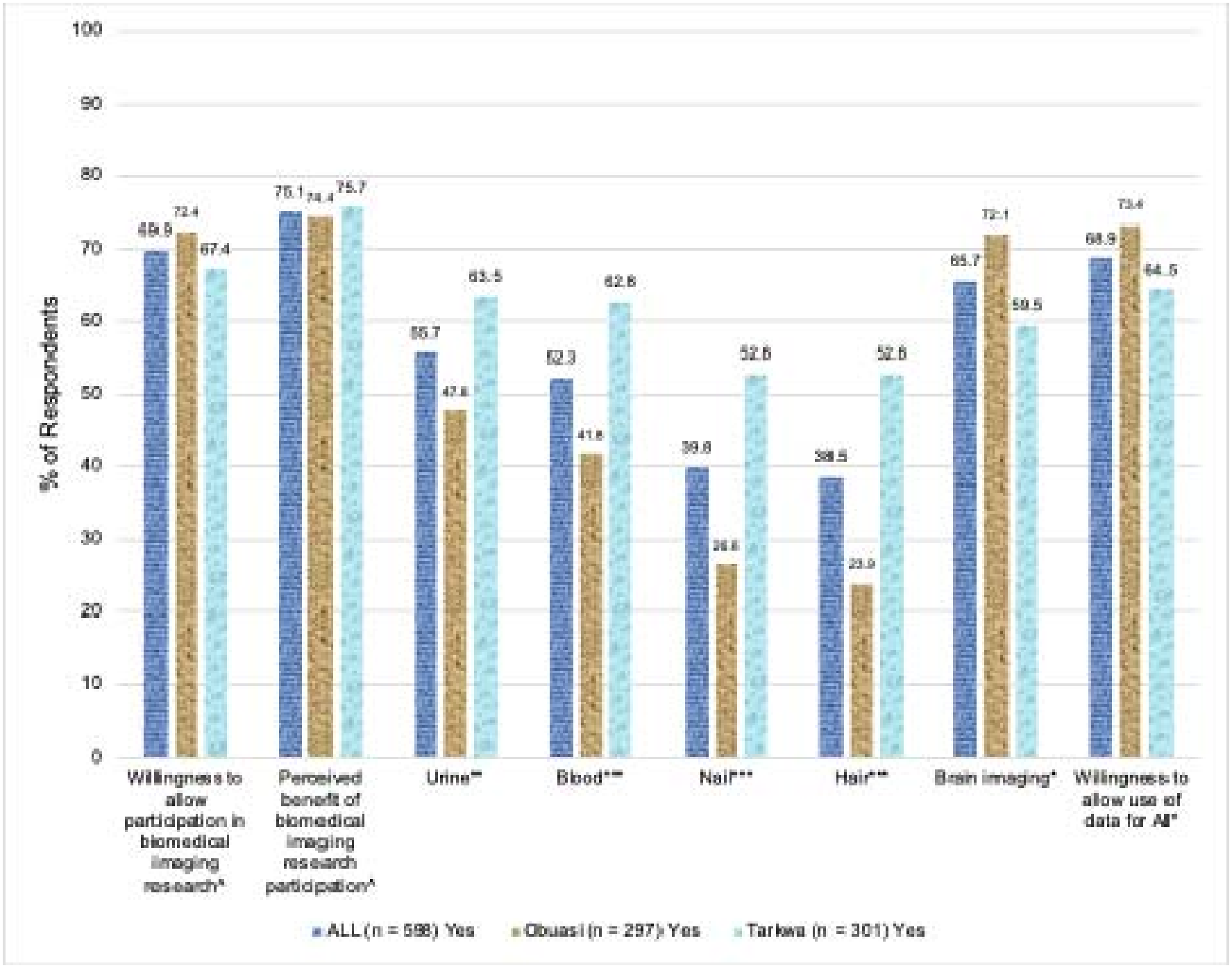
Plot shows willingness to participate in biomedical research in relation to the risk of symptoms associated with heavy metal exposures due to galamsey. ^: p = 0.187-0.706; *: p = 0.001-0.018; **: p = 0.001; ***: p < 0.0001; ^: p = 0.229 (difference between participants in Obuasi and Tarkwa).

## Discussion

In summary, our results showed that stomach cramps/pain and fatigue emerged as the most commonly reported symptoms. Stomach cramps, nausea, and vomiting are key indicators of symptoms associated with heavy metal exposures, including As, Cd, Pb, Hg and overexposure to Cd and Hg may cause fatigue (National Organization for Rare Disorders, 2024). Comparatively, the higher prevalence of fatigue, stomach pain, and vomiting in Obuasi versus the more modest symptom patterns in Tarkwa may argue for place-based exposure differences, but healthcare-access factors could also partly account for these disparities. Furthermore, for symptom clustering, about half of participants reported multiple complaints, reinforcing the possibility of cumulative environmental stressors. Research indicates that individuals residing near mining operations, particularly mountaintop removal sites, report significantly higher rates of multiple, co-occurring illnesses compared to non-mining communities (Hendryx et al., 2018). We also found that nearly half of respondents (48%) attributed recent illness to contaminated water or food. Yet most perceived low vulnerability to water- or food-borne diseases (61.2%) with high rating of water and food as being unsafe. This morbidity-perception mismatch aligns with studies from Ghanaian mining areas showing heavy-metal contamination alongside inconsistent risk awareness (Boahen, 2025; Boakye et al., 2025). Obuasi participants reported significantly higher illness rates and perceived water/food unsafety than those in Tarkwa, reflecting greater environmental degradation in established mining sites.

Further, most respondents perceived high risk of symptoms associated with heavy metal exposures from illegal mining to their health, with Tarkwa significantly higher than Obuasi. Water-source contamination concerns were also elevated overall, peaking in Tarkwa over Obuasi. Ghana government institutions have raised serious concerns over these levels, which are severely polluting treatment sources, resulting in high turbidity, increased operational and maintenance cost, and rendering traditional treatment methods insufficient (Ghana Water Company Limited, 2026; Public Utilities Regulatory Commission, 2026). High concern also persisted regarding consumed food/water contamination; again this was higher in Tarkwa than Obuasi. Studies have documented high mercury burden and health risks in both Tarkwa and Obuasi alluvial mining zones (Bansa et al., 2017; Gbeli et al., 2025). Participants ranked regular water/food testing for heavy metals highest overall, followed by advanced water treatment and public awareness campaigns. Obuasi residents prioritized treatment technologies first, then testing and awareness while Tarkwa reversed testing and awareness. These preferences align with calls for monitoring and remediation in Ghanaian mining areas to mitigate bioaccumulative metal risks (Mensah et al., 2025).

We also observed that most respondents (69.9%) expressed willingness to participate in biomedical imaging research on symptoms associated with heavy metal exposures, with 75.1% believing it could address related health impacts. This high acceptance likely reflects community demand for objective diagnostics in heavy metal polluted settings. Participants were more willing to provide biospecimen, particularly urine and blood. This is consistent with other studies that demonstrated strong willingness to donate biospecimen and clinical data for biobank research (Domaradzki et al., 2024; Gao et al., 2025). Alongside, we also found strong willingness not only to participate in brain imaging but also to allow their data to be used for AI. Data sharing for AI development provides an opportunity for unbiased algorithm development and contribution to AI application in medical imaging devices to the benefit of patients. Studies have demonstrated that there is strong support for allowing these data to be shared and used in AI development (Kim et al., 2019; McGhee et al., 2025). But there have been reports of patients’ low levels of prior knowledge about AI (McGhee et al., 2025; Aggarwal et al., 2021). However we observed a few disparities in these patterns across both sites wherein those in Obuasi were less willing to provide blood nail and hair samples compared to those in Tarkwa for such hypothetical research purposes.

### Self-reported symptoms and Predictors of Biomedical Research Participation

Participants who experienced recent gastrointestinal symptoms (stomach cramps/pain, vomiting, diarrhoea) were significantly less willing to provide urine, blood, or hair samples, while those with vomiting and cramps alone were less willing to provide nail samples. These findings align with prior research on biospecimen donation attitudes, where acute illness reduces participation due to barriers like physical burden, cultural/religious beliefs, low awareness, privacy fears, and commercial misuse concerns (Domaradzki et al., 2024; Bosire et al., 2025). We also posit that gastrointestinal illness may further heighten caution or perceived vulnerability to heavy metal toxicity in mining communities. Our findings also suggest that individuals with recent stomach pain may perceive themselves as particularly unwell or vulnerable, fear that imaging might uncover serious pathology, and the potentially long-time MRI acquisition protocols. Since Ghana’s MRI scanners are disproportionately concentrated in the capital (Piersson and Gorleku, 2017), this is also likely to pose access barriers in rural mining areas. Nevertheless, feasibility for MRI studies exists, given the availability of advanced imaging techniques nationally (Piersson et al., 2025). These factors likely contributed to reluctance to undergo brain imaging. This is consistent with prior work on symptom-related avoidance of diagnostic evaluation (Van Oudenhove et al., 2007).

In contrast, fatigue was associated with greater willingness to participate in brain imaging and allow data use for AI. While this is surprising, we speculate that fatigue’s non-specific and chronic nature may prompt proactive help-seeking for underlying neurological threats like heavy metal encephalopathy, unlike acute stomach pain’s immediate, visceral aversion to invasive diagnostics that could confirm gastrointestinal toxicity. But studies have also suggested that engagement in brain health research is driven by altruism, perceived benefits, trust in researchers, and better understanding of neurological disorders such as Alzheimer’s disease and related dementias (Bosire et al., 2025; Raelly-Muze et al., 2025).

While our study showed increased willingness to allow data use for AI, ethical concerns persist regarding controversy over non-consensual or undisclosed data procurement for AI development. In addition, privacy risks from repurposing consented data beyond original disclosures also remains crucial (Harris et al., 2023).

### Symptom Burden, Illness Experience, Safety of Water/Food, and Predictors of Biomedical Research Participation

Our finding that individuals who had more frequent food-related illness (≥2 episodes) in the past 12 months were less willing to provide urine, blood, and nail samples may indicate avoidance of further medical scrutiny. This reluctance could reflect fear of diagnosis, negative prior healthcare experiences, or a sense of “illness fatigue,” whereby those who feel frequently unwell prefer to disengage from additional medical or research encounters. This finding aligns with evidence that negative healthcare experiences impair patients’ physical and psychological well-being, fostering suffering and disengagement from health-related activities (Eriksen et al., 2023). Participants perceiving greater vulnerability to water- or food-borne diseases were more willing to provide urine, blood, nail, and hair samples, a pattern also pronounced among those that indicated their food as unsafe. This likely reflects heightened concerns about contamination and health risks that motivate research participation. As such, the pattern aligns with the Health Belief Model, wherein perceived susceptibility and severity of threats drive protective actions (Becker, 1974; Janz & Becker, 1984). Participants in Obuasi who perceived greater vulnerability to water- or food-borne diseases were more willing to participate in brain imaging, whereas no such association emerged in Tarkwa. Such site-specific effect may reflect differing risk-perception dynamics. Willingness to engage in neuroimaging studies, such as MRI or functional MRI, is shown to be influenced by a combination of personal, structural, and psychological factors (Wu et al., 2024b).

### Public Concern for Health and Predictors of Biomedical Research Participation

In Obuasi, greater concern about heavy metal contamination in consumed food or water from illegal mining activities predicted lower willingness to provide urine samples, whereas no such association was observed in Tarkwa. We speculate that this site-specific reluctance may reflect chronic exposure normalisation. This can be tied to Obuasi’s well-documented legacy of severe soil and water pollution from long-standing mining operations (Akoto et al., 2018). Further, in both communities, participants who expressed greater concern about contamination of local water sources from illegal mining were more likely to volunteer nail sample, suggesting that perceived environmental risk may influence willingness to provide biospecimens. Toenails and fingernails, as keratinized matrices with slow growth rates, can integrate and retain heavy metals over extended periods, thereby serving as useful biological indicators of cumulative exposure rather than only recent contact (Li et al., 2025). Evidence from Ghana supports this rationale, where in mining-affected communities, total mercury concentrations measured in fingernails, alongside urine and hair, more effectively discriminated individuals residing near artisanal mining and mercury pollution sources from those living in distant, less-contaminated areas (Kwaansa-Ansah et al., 2019).

## Strengths and Limitations

We believe that our study demonstrates several strengths. First, this study provides a rare population-level window into how communities living with the daily realities of ASGM simultaneously experience high symptom burden, recognise environmental danger, yet often feel personally invulnerable to its health consequences. As the first study on the continent to integrate risk perception, lived symptoms, and imaging/biomarker research willingness in ASGM-impacted communities, it begins to fill a critical gap between environmental health surveillance and community-anchored neuroscience. Second strength lies in the granular, place-sensitive design that compares Obuasi and Tarkwa, revealing that “ASGM exposure” is not a uniform experience but a spectrum shaped by local histories, ecologies, and health-system interfaces. Finally, the study repositions low-resource communities as proactive partners in advanced neuroscience, rather than passive recipients of risk. By empirically mapping how specific symptoms, risk perceptions, and trust in mitigation measures shape participation decisions, our study creates a roadmap for ethically grounded neuroimaging and biomarker studies that are co-designed with, rather than imposed upon, ASGM-affected populations. This helps align emerging African neuroscience infrastructure with the priorities of those most exposed to neurotoxic harm.

Our study is also not without limitations. First, we did not provide any brain disease that is directly linked with heavy metal exposures. Evidence from other contexts indicates that stated willingness for hypothetical tests tends to exceed actual uptake once such tests become available (Roberts, 2000). Second, the sample is not representative of the wider population because many participants were recruited through convenience methods, increasing the risk of selection bias and limiting the generalisability of the findings, and a cross-sectional design precludes causality between exposure, perception, and participation. Fourth, self-reported data risk recall and social-desirability biases, potentially underestimating true symptom burden. Fifth, non-specific symptoms such as stomach cramps and fatigue are among the least diagnostically specific findings in clinical medicine and are equally consistent with infectious disease, nutritional deficiency, or parasitic illness, and so caution should be exercised in interpreting the findings. Then, there is the absence of biomarkers (e.g., biospecimen heavy metal levels) or imaging confirmation (e.g., MRI evidence of neural deposition) means study participants’ self-reported symptoms and attributions to toxicity remain inferential. Finally, we did not include a control group, preventing direct comparison with individuals outside the target population. However, comparable data are currently being collected in non-mining communities.

## Conclusion

Our study illuminates a critical tension in Ghanaian ASGM communities: pervasive self-reported morbidity from contaminated water and food contrasts with inconsistent risk perceptions. This is likely reflecting chronic exposure normalisation in long-established mining areas. In addition, this study signals community readiness for advanced diagnostics, including biomedical imaging and biospecimen research; however continuous community engagement to heighten participation remains crucial. High community concern over heavy metal threats drives endorsement for government interventions which includes monitoring, remediation, and education.

## Data Availability

Research participants did not authorise releasing their data.

## Policy Implications

These findings compel a two-pronged strategy. Policy must operationalise community priorities - routine water/food surveillance, affordable remediation technologies, and risk-communication campaigns. These steps can potentially disrupt bioaccumulative pathways and restore trust in galamsey-ravaged areas. In addition, the integration of hotspots into national early-warning systems could pre-empt toxicity cascades.

Furthermore, future research may capitalise on 70% imaging willingness by launching multimodal longitudinal cohorts, pairing validated biomarkers (blood/urine metals) and MRI (neural deposition) with non-mining controls to quantify exposure-response relationships..

## Acknowledgement

Preliminary findings from this study were presented at the 2026 Minoritised Life Scientists Future Forum, held at the Edinburgh International Conference Centre, UK from 23-25 March, 2026. We thank the attendees for their valuable feedback.

